# Bridging the Gap Between Evidence-Informed and Practice-Informed Knowledge: A Qualitative Study of Information Sources for Navigating Clinical Uncertainty in Trauma Care

**DOI:** 10.64898/2026.12.03.26369577

**Authors:** Sarina Suzanne Nabil Mansour, Morgan Ashley Krause, Kirsten Senturia, Abirami Muthumani, Brendon Frankel, Chavi Rehani, Diana T Sherifali, Nobhojit Roy, Ashley N. Moreno, Lacey N. LaGrone, Al B. Benson, Pamela Bixby, Stephanie Bonne, Eileen M. Bulger, Jennifer Marie Chastek, Chelsea Church, Elizabeth Anne Clark, Todd W. Costantini, Nicholas Paul Cozzi, Kimberly A. Davis, Tomas Drabek, Brian John Eastridge, Evert Austin Eriksson, Susan Lynn Evans, Shannon Marie Foster, Brendon Mark Frankel, Hannah K. Galvin, Jasmine Garces-King, Jeffrey Michael Goodloe, Jenny M. Guido, Katheryn Grider, Jennifer L. Hartwell, Elliott R. Haut, Laura Sabine Johnson, Alyssa B. Johnson, Suren Kanayan, Christopher Scott Kang, Anai N. Kothari, Morgan Ashley Krause, Kelly L. Lang, Jessica Marie Lee, Philipp Lirk, Halinder S. Mangat, Debra M. Marvel, Christopher P. Michetti, M. Victoria P. Miles, Charles Mock, Vicki Moran, Ashley N. Moreno, Priyansh Prakash Nathani, Nobhojit Roy, Katherine Theresa Flynn-O’Brien, Jennifer Anne Pekarek, Michael Allen Person, John Kenneth Petty, Michelle A. Price, Bradford L. Ray, Diane Redmond, Chavi Rehani, Linda Kate Reinhart, Amy Richardson, Shannon Rosenauer, Rowan Rice, Babak Sarani, Sebastian D. Schubl, Erica Shelton, Jonathan Daniel Stallings, Deborah M. Stein, Erik G. Van Eaton, Cynthia Lizette Villarreal, Jennifer J. Ward, Jeffrey Lee Wells, James “Tripp” E. Winslow, Lydia M. Wood, Arnold D. Wynn

## Abstract

**Introduction:** Clinical uncertainty is inherent to trauma and acute care surgery. Clinicians make time-sensitive decisions amid differences in patient populations, available resources, and practice settings. Although evidence-informed knowledge such as clinical practice guidelines and published literature provides an important foundation for clinical decision-making, it may not fully address the contextual demands of individual cases. This creates a need for practice-informed knowledge such as Communities of Practice and peer consultations.

**Methods:** Using qualitative focus groups, we investigated how clinicians navigate clinical uncertainty and prioritize information sources using the MoSCoW (Must Have, Should Have, Could Have, Won’t Have) framework. Sources were categorized as essential (Must Have), valuable but non-essential (Should Have/Could Have), or unsafe or unacceptable (Won’t Have). Data were thematically coded to identify perspectives on the value, limitations, and integration of information sources.

**Results:** Participants identified clinical practice guidelines and published literature as essential sources for navigating clinical uncertainty, while recognizing that recommendations may require adaptation based on context. Communities of Practice provided complementary experiential and context-specific knowledge, when evidence was limited or guidance required modification. Discussions highlighted sequential and parallel approaches to integrating evidence-informed and practice-informed knowledge. Artificial intelligence was viewed as useful for locating and summarizing information, although concerns about accuracy, bias, trust, and clinical accountability limited its acceptability. Social media, open-edit platforms, and outdated or resource-agnostic guidance were considered unacceptable. Participants identified physical resources, staffing, institutional capacity, and timely access as factors influencing clinical decision making.

**Conclusions:** These findings support an approach in which clinicians recognize the value and limitations of evidence-informed and practice-informed knowledge. Participants remain willing to consider information outside their preferred source. Supporting clinicians in developing trusted Communities of Practice and skills to integrate information sources may help bridge the gap between evidence-informed and practice-informed knowledge in trauma care.

**What is already known on this topic:** Trauma clinicians rely on both evidence-informed and practice-informed knowledge when navigating clinical uncertainty. While both information sources offer value, it is unknown how to best integrate the two for optimal decision making.

**What this study adds:** This study recommends approaches to bridging the gap between evidence-informed and practice-informed knowledge to provide safe and high-quality care that is context-specific.

**How this study might affect research, practice or policy:** These findings may inform approaches to integrating evidence-informed and practice-informed knowledge to support decision making during clinical uncertainty in trauma and acute care surgery.

## INTRODUCTION

In trauma and acute care surgery, clinical uncertainty is an inherent and pervasive reality.^1,2^ Often, patients present with multiple injuries and incomplete patient data, leaving clinicians with limited time to assess and determine the appropriate courses of treatment.^3,4^ Clinicians may encounter situations in which evidence is conflicting or where multiple management strategies may exist.^1^ Uncertainty is therefore not a consequence of inadequate knowledge, but an inherent feature of decision making in the complex and time-sensitive environment of trauma care.

Trauma clinicians turn to multiple information sources when navigating clinical uncertainty, many of which are evidence-informed, including peer-reviewed literature, clinical practice guidelines and other published expert guidance (Note: we use the term “evidence-informed guidance” going forward). Additionally, many clinicians seek recommendations from colleagues or peer networks, often called Communities of Practice (CoPs), (hereafter CoP knowledge). While evidence-informed medicine provides clear structure and trusted evidence, peer consultation can provide rapid, contextualized, and experience-based knowledge that complements and fills gaps in formal evidence.^5^

While evidence-informed guidance and CoPs can each provide clarity, they have limitations. Evidence-informed guidance provides foundational knowledge that may not address uncommon or complex clinical scenarios and may reflect biases introduced during the generation, interpretation, and application of evidence.^6^ Furthermore, recent work has highlighted limitations in the applicability, accessibility, and usability of trauma guidance and the ongoing challenge of managing uncertainty when clear evidence-informed recommendations are unavailable.^7^ Many trauma clinicians encounter challenges when clinical guidance inadequately accounts for differences in resources, staffing, infrastructure, and context. Reliance on CoP knowledge may also introduce bias or inaccurate information requiring clinicians to have high levels of experience, knowledge, and trust to adequately vet all information sources.

The objective of this study was to identify how this gap between evidence-informed guidance and CoP knowledge could be bridged when navigating uncertainty in trauma and acute care surgery. Using the Must-have, Should-have, Could-have, and Won’t-have (MoSCoW) prioritization method,^8,9^ we evaluated trauma care experts’ perceptions of, and preferences for, essential information sources when navigating clinical uncertainty. Our aims were: 1) to identify which information sources clinicians considered essential, which were valuable but not essential, and which were unsafe or unacceptable; 2) to understand these viewpoints specifically within the context of decision making during complex and time-sensitive trauma care; and 3) to elucidate ways evidence-informed guidance and CoP knowledge could be integrated.

## METHODS

### Study Design and Research Personnel

This IRB-approved (#24-0047) qualitative study took place in conjunction with the third *Design for Implementation: The Future of Trauma Research & Clinical Guidance (DFI)* Conference, held at the American College of Surgeons Headquarters in Chicago, Illinois. The phenomenological research assessed participants’ subjective experiences through focus groups.

The research team included an MPH candidate (SM), nurse researchers (MK, DS), a medical anthropologist (KS), a program manager (ANM), trauma surgeons (LL, NR), trainee researchers (AM, BF, CR), and professional facilitators (AR, SR, CC, KG).

Data were collected February 25-26, 2026, through eight focus groups on Day 1 and two on Day 2. All facilitation was by team members trained in data collection and previously unknown to participants. Data were analyzed and synthesized by SM and MK, with methodological guidance from KS.

### Sample and Procedure

Conference attendees were invited via the network established through the first two years of the DFI conference, and included a diverse group of clinicians, researchers, technologists, and policy experts.^10,11^ Sixty-seven key partners attended in person, and up to 62 online . All in-person conference attendees participated in Day 1 focus groups with no further eligibility criteria. Seven in-person one-hour focus groups were organized according to professional role (e.g., three MD, MD leadership, nursing leadership, public health researchers and information scientists, patients and patient advocates) to encourage free discussion of shared experiences and allow comparison of professional roles during data synthesis. All eight virtual attendees participated in a single combined focus group on Day 1. Although many attendees could fit into more than one grouping based on their professional interests, we attempted to categorize participants according to their primary professional identification. During Day 2 of the conference, attendees were offered the opportunity to participate in one-hour follow-up focus groups. The two focus groups on Day 2 included a mix of professional roles to facilitate dialogue across perspectives and identify potential ways to accommodate differing comfort levels with information sources while navigating clinical uncertainty in trauma care. No non-participants attended focus groups.

Informed consent was obtained from all participants, and attendees were not compensated for focus group participation. Sample size was determined by the number of attendees at the conference, intending only that our findings be representative of clinicians analogous to attendees. We achieved data sufficiency with eight focus groups on Day 1 and two focus groups on Day 2, determined by SM and KS. This report conforms to the Consolidated Criteria for Reporting Qualitative Research (see supplement item 1 for complete checklist).^12^ Participant confidentiality was prioritized throughout the study.

### Focus group guides

We developed semi-structured focus group guides informed by the MoSCoW prioritization method,^8,9^ providing a consistent structure for comparing clinicians’ perceptions of essential information sources while allowing priorities to emerge from their individual perspectives and experiences.^13^ Instruments were reviewed by experts on the research team (MK, DS, NR) and revised according to their input.

Day 1 guides explained the MoSCoW method and defined key concepts relevant to the study. Questions addressed perceptions of which information sources were essential or “must have,” desirable or “should/could have,” and unacceptable or “won’t have” when navigating clinical uncertainty in trauma and acute care settings. Closing questions asked what truly matters when navigating clinical uncertainty and acceptable ways to integrate different information sources.

Day 2 guides summarized the Day 1 discussions, then asked how to bridge the gap between information sources to provide safe care and what might be possible future research topics.

### Survey procedures

Microsoft Forms (Microsoft 365, V2505) survey links were sent via email to all in-person and virtual attendees to gather demographic (professional role, practice setting, and location) and attitudinal data related to other conference activities. Additional details of the survey procedure are detailed elsewhere in this supplement.^14^ All data were collected in English.

### Data Analysis

All focus groups were recorded, transcribed, and uploaded to Dedoose Version 9.0.17 (Sociocultural Research Consultants, Los Angeles, California) for coding and analysis ^15,16^ employing procedures outlined by Braun and Clarke.^17^ It was not feasible for transcripts to be reviewed by participants. A multi-step approach was used to iteratively develop the codebook, including deductive codes extracted from study goals, instruments, and frameworks, and inductive codes emerging from review of transcripts. Steps included: initial codes derived from study goals; codes augmented by a reading of two transcripts; codes tested on two additional transcripts by both coders; codebook edited until exhaustive but manageable.

Each transcript was open coded by both coders (SM, MK) separately. Differences were resolved by discussion to 100% agreement. During synthesis, coded excerpts were systematically summarized into themes and subthemes with associated quotes.

Conference demographic data were compiled and tabulated in Microsoft Excel (Microsoft Corporation, 2018).

## RESULTS

Complete demographics of the conference participants have been published elsewhere in this supplement and are available in Supplement Item 2.^14^ Seventy-seven attendees completed the survey: most were physicians (62%), 45–64 years (61%), white (82%), worked at a verified or designated trauma center (75%), and represented Level I trauma centers (84%). Gender was evenly distributed. Attendees included 16 (21%) non-clinicians (researchers and patients).

We present our qualitative findings across six themes: physical resources and context; information sources; integration of resources; quality and evaluation of information; psychological safety and power dynamics, and final what truly matters. Example quotes for each theme are in Tables 1–6 and identified by Day 1 or Day 2, professional role of participants, and focus group number. Additionally, supplement item 3 is a figure illustrating responses categorized by the MoSCoW framework.

**Table 1:** Physical Resources and Context.

| Illustrative Quote |
|---|
| Quote 1a.1: “I think you need to know your trauma system and where you're going to, if you don't have the resources, where you're going to send a patient and what the transport capability is and how you activate that.” Day 1-MD3 |
| Quote 1a.2: “So I think it just depends on, again, it's all contextual.... It depends on where you are and what your needs are...., you have to put it into context.” Day 1-MD1 |
| Please note grammar, dialect, filler words, minor typos, etc. in the transcription were intentionally left in quotes to preserve integrity of the comment |

**Table 2:** Information Sources.

| Subtheme | Illustrative quote |
|---|---|
| Evidence-informed Information Sources | Quote 2a.1: “…anything I need a guideline for, I'm not keeping. It's variable. Again, it's contextual. You have to say, where am I at, and I'm gonna say that if I have a, level one to the resident, what they need to know and be able to look up is a little different than when I'm talking to a family practice doc in the middle of nowhere.” Day 1-MD1 |
| Guidance Modification | Quote 2b.1:“…sometimes the same suggestion isn't feasible from patient to patient and so that's the art of medicine, I would argue.” Day 1-MD2 |
|  | Quote 2b.2:“…you have to start with truth and then adjust from there.” Day 2- MixedProfession FG1 |
|  | Quote 2b.3: “…whatever's in the guidelines, I think we don't need to touch it, because that's the holy grail.” Day 2- MixedProfession2 |
|  | Quote 2b.4: “If we would have had a wonderful one single guideline for the world, that would have been the most beautiful thing. But that's not possible… and that's why we seek peer networking.” Day2- MixedProfession 2 |
| Communities of Practice Information Sources | Quote 2c.1: “I would also argue that there's a whole lot of guidelines that can't be written because there is no evidence, and that's a place where this community of practice approach would be very, very valuable.” Day 2- MixedProfession 1 |
|  | Quote 2c.2: “I think 'legitimize' is a word that I think is important to pull out here because … we already do this. I field questions from people all over the world about 'hey what would you do about in this particular situation with these particular constraints?' and I ask similar questions of my peers. So it's happening but we don't acknowledge that it's happening.” Day 2- MixedProfession 1 |
|  | Quote 2c.3: “I think because we all have trained at different places and have different networks just from our own sort of alumni experience, if you want to call it that, I think you do have the ability to tap into certain sort of varied kind of experiences based on your connections.” Day 2- MixedProfession 1 |
| Artificial Intelligence | Quote 2d.1: “We need to recognize that just like we're teaching medical students about research and how to read a paper and be suspect of whether the conclusions make sense, if the method seems faulty or not, that we really should have kind of career graduated training programs, whether you're a senior person who's just now getting on the AI bandwagon, maybe that's a training from a junior partner to the senior partner on how to use it, something else for medical students.” Day 1-ResearchGroup |
|  | Quote 2d.2 “I don’t think any of us would say that we would want AI trying to make those decisions, because it’s so clinically nuanced, and I don't think it ever could, because quite frankly, there's no right answer.” Day 1-VirtualGroup |
|  | Quote 2d.3 “as this new technology, you know, kind of pops out, it's somewhat unregulated right now, and you've got, you know, some, maybe some younger you know, physicians that are used to using ChatGPT to do everything. And that's a, that's a, that's a red flag, right? From my perspective.” Day 1-PatientGroup |
| Clinical Knowledge and Experience | Quote 2e.1: “You're not pulling up guidelines those first five, 10 minutes in the trauma bay. You're just not. You're relying on your knowledge, training, experience, ATLS [Advanced Trauma Life Support]. You're relying on your principles because you don't know what's wrong with the patient yet, necessarily. And you have to treat each patient the same way based on experience, based on the standard approach to an injured patient.” Day 1-MD1 |
|  | Quote 2e.2: “Look at a patient who comes in and know how to practice medicine based on experience. Not just based on looking at a tool, or being dependent on what they see in front of them in the electronic health record, is important and an important part of training.” Day 1-VirtualGroup |

**Table 3:** Integration of Resources.

| Illustrative Quote |
|---|
| Quote 3a.1:“Start with the evidence. And then where there's no evidence, then look to your peer communities of practice to guide, you know, the next steps.” Day 2-MixedProfession 1 |
| Quote 3a.2: “It seems like the guidelines, as they have been done over the past many years, are very rigid. Narrowly focused and a small setting. And peer networks are adaptive. They're more timely because they don't take so long to get over the finish line. They're quickly accessible, like on WhatsApp or Facebook or established communities of practice. And so there's a clear role for both in the practice of medicine.” Day 2-MixedProfession 2 |
| Quote 3a.3: “What we haven't decided is, is it also our mission to provide clinicians for how to use communities of practice resources?” Day 2-MixedProfession1 |
| Quote 3a.4: “I don't want to say that peer networks are less because they could be more in the right setting, much more valuable. So maybe they're not stepwise as they are parallel, but just really highlighting that.” Day 2- MixedProfession 2 |

**Table 4:**
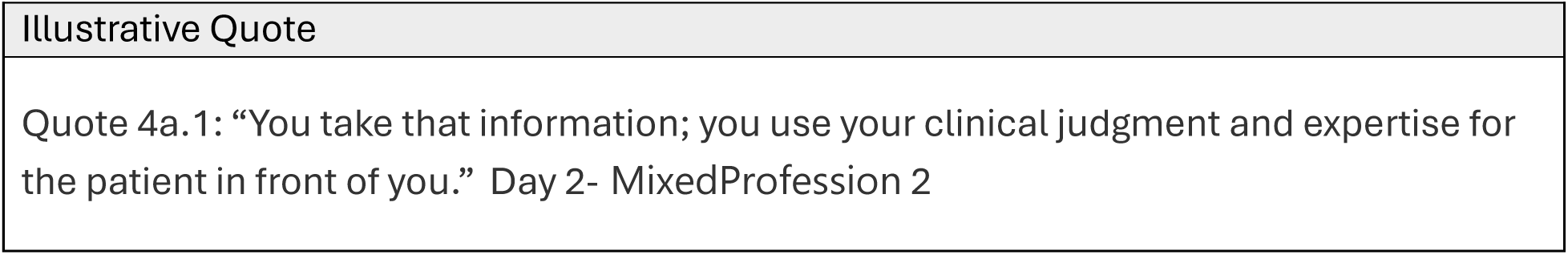
Ǫuality and Evaluation of Information.

| Illustrative Quote |
|---|
| Quote 4a.1: “You take that information; you use your clinical judgment and expertise for the patient in front of you.” Day 2- MixedProfession 2 |

**Table 5:** Psychological Safety and Power Dynamics.

| Illustrative Quote |
|---|
| Quote 5a.1: “I think it is important that, particularly with an experienced, capable, competent team, that they share information really fluidly in respect to, even if they think it may be unpopular.” Day 1-MDLeadership |
| Quote 5a.2: “In moments of clinical uncertainty, I just want my colleagues to know, like, this is a moment of clinical uncertainty. There is no right best answer, but we're on the same team. I'm trying hard, I'm working hard, and we're all in this together to do as best for this patient.” Day 1-MDLeadership |
| Quote 5a.3: “I can think of three things that would be critical addressing clinical uncertainty. First is an attitude of humility. Being able to recognize when you have that uncertainty and asking for help.” Day 1-MD2 |
| Quote 5a.4: “There's a push-pull between teamwork and hierarchy in what we do. And so, and it can be very nuanced. Like when we need the team and when we need hierarchy can be very nuanced. It's not, you know, it's not a democracy in the trauma bay.” Day 1-MDLeadership |
| Quote 5a.5: “Certain things are there when you have to negotiate between life and [limb]. There's an entire ethical dilemma which comes in with every decision that you make that you will have a person with less quality of life.” Day 1-ResearchGroup |

**Table 6:** What Truly Matters.

| Illustrative Quote |
|---|
| Quote 6a.1: “Get comfortable being uncomfortable with the fact that you have to manage uncertainty all the time.” Day 1-MD1 |
| Quote 6a.2: “...a strong knowledge base and physical assessment skills and knowing when to reassess things....” Day 1-MD2 |
| Quote 6a.3: “Trust in what you have. Trust in yourself that you're making the best decision that you can make at the moment, right?” Day 1-ResearchGroup |
| Quote 6a.4: “The best you can try to do is minimize the risk with the knowledge that you have and be transparent about it.” Day 1-PatientGroup |

### Physical resources and context

Though facilitators did not ask about physical resources, every focus group highlighted their importance along with system capacity. Frequently identified physical resources/aids included: blood, Broselow tape, medications, and medication dosage tools. System capacity factors (access to additional staffing, radiology, and operating room) were seen as critical to decision making. Practice setting in turn impacted resources and capacity, ultimately creating a disparity in accessibility of resources (Quote_1a.1).

The applicability of an information source was heavily influenced by the specific practice setting, including available physical resources, patient population, and specific clinical scenarios (Quote_1a.2). Participants emphasized that information developed in one setting may not always translate directly to another, limiting what could realistically be implemented.

### Information Sources

#### Access to information

Participants repeatedly mentioned that access helped determine a source’s usefulness in clinical practice. Barriers included paywalls, lack of access to academic libraries outside of training, language barriers, and time required to locate or navigate information. Sources could not function as needed if not freely and readily accessible to clinicians.

#### Evidence-Informed Information Sources

Focus groups unanimously agreed that an essential “must-have” information source was evidence-informed information. Specifically, clinicians emphasized the foundation that clinical guidance offered when making patient care decisions, while acknowledging that care plans did not always follow clinical guidance exactly due to variability in patient scenarios and practice setting (Quote_2a.1).

Participants named published literature as essential for navigating clinical uncertainty although time constraints, particularly during acute trauma care, often limited literature review. PubMed was a valuable but non-essential resource for quickly locating current literature, specifically for trainees seeking background information before consulting with attending physicians. Textbooks and online resources that aggregated published literature were identified as useful, time-efficient alternatives to searching for individual articles.

#### Clinical Guidance Modification

Focus groups highlighted the importance of clinical guidance modification when recommendations were not feasible within local resource, institutional, or patient-specific contexts (Quote_*2b.1).* Participants emphasized that clinical guidance should generally serve as the starting point (Quote_2b.2), with adaptations made when local circumstances prevent adherence. Some participants declared clinical guidance to be adaptable, providing options for various settings rather than requiring extensive modification, while appreciated clinical guidance as it currently existed (Quote_2b.3) and emphasized using multiple information sources to inform one another. CoP networks were commonly identified as a resource for discussing and determining how to adapt established clinical guidance to fit a specific clinical circumstance (Quote_2b.4).

#### Communities of Practice Information Sources

We did not ask focus groups to define CoP, but definitions emerged as participants discussed what CoPs offered as information sources. Terminology varied from “peer network” to “Communities of Practice” to “practice-informed knowledge,” all coming via in-person conversations, texting, phone calls, emails, and videos posted by clinicians either personally known or members of groups to which the seeker belonged.

Within focus groups, CoP knowledge was initially described as a valuable but non-essential information source; however, through discussion, participants increasingly asserted the value of peer networks and acknowledged their own reliance (Quote_2c.1, Quote_2c.2).

Participants again highlighted the influence of practice setting on the effectiveness of CoP knowledge, specifically emphasizing the construction of a CoP. Key components included timely accessibility, experience with specific clinical situations, similar resource settings, and local context. These characteristics of a peer network allowed adaptation to different resources, patient populations, and practice settings, particularly when clinicians use multiple peer networks (Quote_2c.3). Participants also identified potential bias within peer networks: clinicians may rely on their existing inner circles, and credibility of individuals in online platform discussions may be difficult to assess. Despite concerns, participants recognized networks as valuable and adaptable. They emphasized the importance of defining these networks, teaching clinicians how to use them effectively, and helping clinicians develop connections with peers who can provide contextually relevant clinical guidance.

#### Artificial Intelligence

Participants identified artificial intelligence (AI) as a rapidly emerging and growing information source in healthcare: AI is viewed as a valuable but non-essential resource, primarily functioning as a support tool when seeking out or vetting information sources. AI had potential to efficiently access, summarize, and extract information from clinical practice guidelines and published evidence, but during discussions of unsafe, “Won’t Have” information sources, many concerns regarding AI use were raised.

The trustworthiness of large language models was still heavily questioned, and the usefulness of AI depended upon the user knowing which questions to ask, how to structure prompts effectively, and how to clinically vet the output. Training in AI use was identified as a possible emerging part of healthcare education to help clinicians critically evaluate outputs and understand the technology’s limitations (Quote_2d.1).

Participants identified concerns regarding the accuracy, accountability, and appropriate use of AI in clinical decision making. It was noted that AI-generated information may not adequately account for the clinical nuance required in trauma care, including differences in local populations, patient preferences, and ethical considerations (Quote_2d.2). Concerns regarding liability were also raised, with participants emphasizing that clinicians remained ultimately responsible for clinical decisions and outcomes when AI was used to inform care, even if a potential error arose from the model itself. Patient participants expressed discomfort at the idea of clinicians turning to AI for information (Quote_2d.3). Discussions concluded that AI could complement, but should not replace, clinical judgment.

#### Clinical Knowledge and Experience

Participants explained that clinical experience and knowledge were essential for making rapid informed decisions in time-sensitive trauma care (Quote_2e.1). Clinicians described relying on their own clinical knowledge and experience to identify relevant questions, assess patients, and make initial decisions when there was insufficient time to seek outside information (Quote_2e.2).

### Integration of Resources

After identifying essential and non-essential information sources, participants considered their strengths and limitations. Participants discussed how current approaches could be improved to maximize integration and bridge the gap between evidence-informed and practice-informed knowledge.

Participants reported initially sequencing information sources: clinical guidance and published evidence were generally viewed as the starting point, with CoP knowledge used to address evidence gaps or help adapt recommendations to local resources and patient-specific circumstances (Quote_3a.1). Peer consultation was valuable when debriefing challenging cases, allowing clinicians to reflect on decisions and learn from others’ experiences. As with published guidance, time-sensitive trauma decisions may preclude consultation during initial management, making the sequence and accessibility of information sources dependent on the clinical situation.

During Day 2 discussions, participants specifically identified the complementary roles of different information sources in clinical decision making. Evidence-informed sources were reliable and trustworthy, while CoP knowledge provided access to context specifics that could account for differences in clinical scenarios, patient populations, available resources, and practice settings (Quote_3a.2). The ability to connect with clinicians familiar with similar resource settings and local practice contexts was viewed as a key benefit of peer networks. Participants described integrating sources as an opportunity to maximize the strengths of each rather than relying exclusively on one source.

Despite initially describing CoP knowledge as a valuable but non-essential information source, a broader discussion ensued about how CoP knowledge could be more intentionally developed, including how clinicians could build networks for themselves and others. Participants questioned whether greater attention should be given to developing a clear definition of CoP knowledge in medicine and establishing standardization to teach clinicians how to develop and use peer networks effectively (Quote _3a.3).

Participants began describing information sources as complementary to be used in parallel, with greater reliance on evidence-informed vs. practice-informed knowledge depending on the clinical scenario, setting, available resources, and patient needs (Quote_3a.4). Information sources could inform one another, including using practice-informed knowledge to develop local guidance or generate new research. In this way, integration was described not only as using multiple sources to inform an individual clinical decision, but also as an opportunity for evidence-informed and practice-informed knowledge to inform and strengthen one another.

### Quality and Evaluation of Information

Focus groups highlighted that the origin of information (search engines, journals, research methods, and peer networks) shaped reliability and applicability, but source alone did not determine trustworthiness, placing responsibility on clinicians to critically evaluate and verify information before incorporating it into care. This was particularly relevant for information obtained through peer networks and general internet sources, where greater potential for bias or inaccuracy persisted. Vetting information required considering both accuracy and the fit with specific patient or practice context (Quote_4a.1).

### Psychological Safety and Power Dynamics

Participants also emphasized the importance of the team environment in trauma care. Multiple focus groups discussed the psychological safety components of managing clinical uncertainty, particularly highlighting open communication and an inclusive team environment as critical. Clinicians described the importance of feeling comfortable questioning one another, sharing potentially unpopular opinions (Quote_*5a.1), and recognizing that there be no single correct answer (Quote*_5a.2).

Humility, including seeking help and remaining open to the possibility that another team member may have a better approach (Quote_*5a.3),* was seen as essential. Participants described a tension between clinical hierarchy and teamwork, noting that while clear leadership and accountability remained important, senior clinicians should create space for younger team members to contribute and feel heard (Quote_5a.4).

Participants also discussed the ethical and patient-centered dimensions of decision-making during uncertainty (Quote_5a.5). Trauma clinicians were required to make decisions in which risks, benefits, quality of life, and patient preferences must be considered, while recognizing the potential influence of implicit bias.

### What Truly Matters

At the conclusion of the focus groups, participants were asked what truly mattered when managing trauma and acute care surgery patients. They emphasized the uncertainty inherent in trauma care where decision making must occur despite incomplete information (Quote_6a.1). Rather than seeking a single definitive answer, trauma care was a process of weighing risks, benefits, and available information.

Additionally, participants described the importance of having a strong baseline of knowledge, skills, training, and experience to rapidly assess and prioritize patients, particularly when urgency limits the ability to seek additional information (Quote_6a.2). Clinicians highlighted the importance of understanding the purpose and limitations of information sources and tools while maintaining clinical responsibility for decisions.

Trust emerged as an important consideration in discussions of what truly matters: trusting one’s own clinical judgment and ability to make decisions, while also having access to information sources they considered trustworthy (Quote_6a.3).

Participants in the patient focus group emphasized timely assessment and prioritization, consideration of patient wishes, and transparency regarding uncertainty and risk. The goal was seen as minimizing risk and providing the best care possible with the knowledge available, while recognizing that there may not be a single correct approach to a trauma patient (Quote_6a.4).

## DISCUSSION

This study aimed to identify when and how clinicians select essential information sources when navigating clinical uncertainty in trauma and acute care surgery and then how these information sources could be integrated within a willing-to-accept approach that recognizes and maximizes the value of each information source. Supplement Item 4 illustrates the possible approaches to bridging the gap discussed in Day 2 focus groups. Using the MoSCoW method, focus groups explored which information sources clinicians considered essential, which they viewed as valuable but not essential, and which were considered unsafe or unacceptable.

The findings demonstrate that evidence-informed and practice-informed knowledge provide distinct value when navigating clinical uncertainty. Evidence-informed sources provide reliability and established clinical guidance, while practice-informed knowledge provides contextual and experiential knowledge that can account for differences in clinical scenarios, patient populations, resources, and practice settings. Neither source alone consistently addresses the full complexity of clinical uncertainty, creating a gap between what evidence recommends and what a specific clinical context may require.

While evidence-informed medicine was considered essential for clinical decision making, participants acknowledged that recommendations could not always be followed exactly and therefore require modification. The gap between information sources is not only due to a lack of evidence, but the challenge of applying evidence when the circumstances of care differ from those represented in clinical guidance or literature. This highlights the importance of approaches that support the translation of evidence into practice that is appropriate for a specific clinical context.

Participants voiced that CoP knowledge provides access to knowledge that may not be captured in clinical guidance or published literature. Clinicians can develop peer networks that align with their clinical setting, while maintaining multiple networks to access expertise relevant to different patient populations and clinical scenarios. These networks help answer questions and provide expertise on contextual relevance that evidence does not consistently offer. Thus, peer consultation can serve as a bridge between evidence and implementation. Importantly, practice-informed knowledge does not replace evidence; it contextualizes, adapts, and supplements evidence when uncertainty remains.

Bridging the gap does not require establishing a fixed hierarchy between or among information sources, nor choosing one source over the other. It necessitates the ability to integrate sources. During focus groups, two approaches to integration emerged: sequencing and parallel integration. Participants were most comfortable with sequencing information sources, typically beginning with evidence and modifying when needed based on CoP knowledge. However, context may inform a parallel approach to integration in which the relative influence of evidence-informed and practice-informed knowledge shifts depending on the clinical scenario. In a parallel approach, clinicians may rely more heavily on evidence in some situations and more heavily on peer consultation in others, while continuing to consider both sources. Regardless of approach, CoP knowledge should be routinely incorporated as a complementary source during clinical uncertainty to develop care plans that will best serve the patient and clinical context.

Findings suggest a willing-to-accept approach in which clinicians recognize the value and limitations of both evidence-informed and practice-informed knowledge while seeking information outside of their preferred source. This approach encourages clinicians to integrate evidence, expertise, and CoP knowledge to make safe and contextually appropriate decisions under time and pressure when definitive evidence or certainty is unavailable.

### Implication and Future Research

Existing efforts to disseminate and implement evidence-informed guidance provide an important foundation for addressing clinical uncertainty across healthcare settings.^7^ Recent literature on locally adapted guidance similarly emphasizes the importance of contextualization when recommendations are implemented across different practice environments. However, the processes through which guidelines can be most effectively adapted and contextualized remains an area for further research.^7,18^ These findings align with the present study, in which participants described published evidence and clinical guidance as essential sources while also recognizing that their application may require consideration of local circumstances.

These findings have implications for clinician education and practice. Clinicians may need greater support with integration across information sources. Rather than clinicians choosing one source over another, education should help them recognize when contextual knowledge may add value to evidence-informed guidance and how to access that knowledge through trusted peer networks. This is particularly relevant to trauma care, where CoP knowledge can provide an important mechanism for contextualizing evidence and supporting decisions when recommendations do not fully address the circumstances of care.

Future research is needed to define what constitutes a peer network or CoP in trauma care and identify the characteristics that make these networks effective. Although existing literature suggests that CoPs and peer consultation can support knowledge sharing and timely, context-specific guidance, variation remains in how these networks are structured and evaluated.^19,20^ Future work should examine how trauma clinicians across various practice settings can develop peer networks that are credible and complement evidence-informed resources.

### Limitations

Focus group participants were individuals attending the third DFI Conference in the three-year series, representing a convenience sample that does reflect clinicians with an interest in trauma care, clinical decision making, or implementation science, and does not reflect all clinicians who face clinical uncertainty at the bedside, particularly clinicians from low-resource settings, or limited access to evidence-informed guidance and/or support. Although participants in the Day 2 discussions had participated in Day 1 focus groups, formal attendance was not recorded, and participant-level characteristics were not consistently captured, limiting our ability to characterize which professional roles and participants were represented in each discussion.

## Conclusion

Clinical uncertainty is inherent to trauma and acute care surgery and cannot always be addressed through a single information source. Evidence-informed and practice-informed knowledge provide complementary value, with evidence providing reliability and CoP knowledge providing contextual relevance. A willing-to-accept approach may help clinicians integrate these sources without privileging one over the other.

Bridging this gap requires clinicians to be comfortable evaluating and moving between information sources as clinical circumstances change. Future work should focus on developing and evaluating approaches that support this integration, including the intentional development of trusted peer networks.

## SUPPLEMENT ITEMS

**Supplement Item 1.** Consolidated Criteria for Reporting Qualitative Research

**Supplement Item 2.** Demographics of Pre-Conference Survey Respondents

**Supplement Item 3.** MoSCoW Method Results Venn diagram

**Supplement Item 4:** Integration of Evidence-informed and Practice-informed Knowledge Figure

## ETHICS APPROVAL

This study was reviewed by the Colorado Multiple Institutional Review Board, CB F490; COMIRB #: 24-0047 and determined exempt from institutional review board because it was deemed Category 2. Category 2 reads, “Research that only includes interactions involving educational tests (cognitive, diagnostic, aptitude, achievement), survey procedures, interview procedures, or observation of public behavior (including visual or auditory recording) if at least one of the following criteria is met: (A) The information obtained is recorded by the investigator in such a manner that the identity of the human subjects cannot readily be ascertained, directly or through identifiers linked to the subjects; (B) Any disclosure of the human subjects’ responses outside the research would not reasonably place the subjects at risk of criminal or civil liability or be damaging to the subjects’ financial standing, employability, educational advancement, or reputation; or (C) The information obtained is recorded by the investigator in such a manner that the identity of the human subjects can readily be ascertained, directly or through identifiers linked to the subjects, and an IRB conducts a limited IRB review to make the determination required by 45 CFR 46.111(a)(7).” Participants gave informed consent to participate in the study before taking part.

## AUTHOR CONTRIBUTIONS

Design: LNL, ANM, KS, SSNM, DTS, NR

Data acquisition: SSNM, KS, MK, AM, BF, CR

Analysis and interpretation: SSNM, MK, KS

Drafting and Critical Revision: SSNM, KS, MK, AM, LNL, DTS, NR, AM, BF, CR, and the 2026 Design for Implementation (DFI) Authorship Group

Guarantor: LNL

## Disclosure of Artificial Intelligence (AI)

This manuscript includes two Supplementary Figures (Supplements 3 and 4) that were created with the help of Chat Generative Pre-Trained Transformer (GPT)-4 Plus. Artificial intelligence was used to support figure development and improve visual presentation.

## Data Availability

Deidentified data produced in the present study are available upon reasonable request to the corresponding author.

## ACKNOWLEDGEMENTS

The Design for Implementation: The Future of Trauma Research & Clinical Guidance (DFI) conference series was made possible, in part, by a conference grant from the Agency for Healthcare Research and Quality (1R13HS028940-01A1). The views expressed in written conference materials or publications and by speakers and moderators do not necessarily reflect the official policies of the Department of Health and Human Services; nor does mention of trade names, commercial practices, or organizations imply endorsement by the U.S. Government.

The American Association for the Surgery of Trauma, American Burn Association, American Trauma Society, American College of Emergency Physicians, American Society of Anesthesiologists, Eastern Association for the Surgery of Trauma, Chest Wall Injury Society, Orthopaedic Trauma Association, Pediatric Trauma Society, Society of Critical Care Medicine, Society of Trauma Nurses, and Trauma Center Association of America provided travel funds for representatives to attend the 2025 DFI meeting. The Society of Trauma Nurses provided additional financial support. The American College of Surgeons hosted the event in its Chicago offices and provided meeting management, facilities, and audiovisual equipment at no cost to the conference.

Publication of this supplement is made possible by Medical Center of the Rockies, UCHealth (Loveland, Colorado, United States).

## Supplement Item 1

### Consolidated criteria for reporting qualitative studies (COREQ): 32-item checklist

#### Developed from

Tong A, Sainsbury P, Craig J. Consolidated criteria for reporting qualitative research (COREQ): a 32-item checklist for interviews and focus groups. *International Journal for Quality in Health Care*. 2007. Volume 19, Number 6: pp. 349 – 357

| **No. Item** | **Guide questions/description** | **Reported on Page #** |
|---|---|---|
| **Domain 1: Research team and reflexivity** |  |  |
| *Personal Characteristics* |  |  |
| 1. Interviewer/facilitator | Which author/s conducted the interview or focus group? | 17 |
| 2. Credentials | What were the researcher’s credentials? (E.g. PhD, MD) | 1 |
| 3. Occupation | What was their occupation at the time of the study? | 16 |
| 4. Gender | Was the researcher male or female? | NA |
| 5. Experience and training | What experience or training did the researcher have? | 16 |
| *Relationship with participants* |  |  |
| 6. Relationship established | *Was a relationship established prior to study commencement?*<br>. | 16 |
| 7. Participant knowledge of the interviewer | *What did the participants know about the researcher? (e.g. personal goals, reasons for doing the research).* | 16 |
| 8. Interviewer characteristics | *What characteristics were reported about the interviewer/facilitator? (e.g. Bias, assumptions, reasons and interests in the research topic)* | 30 |
| **Domain 2: Study design** |  |  |
| *Theoretical framework* |  |  |
| 9. Methodological orientation and Theory | *What methodological orientation was stated to underpin the study? (e.g. grounded theory, discourse analysis, ethnography, phenomenology, content analysis).* | 16 |
| *Participant selection* |  |  |
| 10. Sampling | *How were participants selected? (e.g. purposive, convenience, consecutive, snowball)* | 16 |
| 11. Method of approach | *How were participants approached? (e.g. face-to-face, telephone, mail, email)* | 16 |
| 12. Sample size | *How many participants were in the study?* | 16 |
| 13. Non-participation | *How many people refused to participate or dropped out? Reasons?* | 16 |
| *Setting* |  |  |
| 14. Setting of data collection | *Where was the data collected? (e.g. home, clinic, workplace)* | 16 |
| 15. Presence of non-participants | *Was anyone else present besides the participants and researchers?* | 16 |
| 16. Description of sample | *What are the important characteristics of the sample? (e.g. demographic data, date)* | 16, 18 |
| *Data collection* |  |  |
| 17. Interview guide | *Were questions, prompts, guides provided by the authors? Was it pilot tested?* | 17 |
| 18. Repeat interviews | *Were repeat interviews carried out? If yes, how many?* | 16 |
| 19. Audio/visual recording | *Did the research use audio or visual recording to collect the data?* | 17 |
| 20. Field notes | *Were field notes made during and/or after the interview or focus group?* | NA |
| 21. Duration | *What was the duration of the inter views or focus group?* | 16 |
| 22. Data saturation | Was data saturation discussed? | 16-17 |
| 23. Transcripts returned | *Were transcripts returned to participants for comment and/or correction?* | NA |
| **Domain 3: analysis and findings** |  |  |
| *Data analysis* |  |  |
| 24. Number of data coders | How many data coders coded the data? | 17 |
| 25. Description of the coding tree | *Did authors provide a description of the coding tree?* | 17 |
| 26. Derivation of themes | *Were themes identified in advance or derived from the data?* | 17-18 |
| 27. Software | *What software, if applicable, was used to manage the data?* | 17 |
| 28. Participant checking | *Did participants provide feedback on the findings?* | 17 |
| *Reporting* |  |  |
| 29. Quotations presented | *Were participant quotations presented to illustrate the themes/findings? Was each quotation identified? (e.g. participant number)* | 18-28 |
| 30. Data and findings consistent | *Was there consistency between the data presented and the findings?* | 28-30 |
| 31. Clarity of major themes | *Were major themes clearly presented in the findings?* | 18-28 |
| 32. Clarity of minor themes | Is there a description of diverse cases or discussion of minor themes? | 18 |

## Supplement Item 2

Demographics of Pre-Conference Survey Respondents (N=77)*

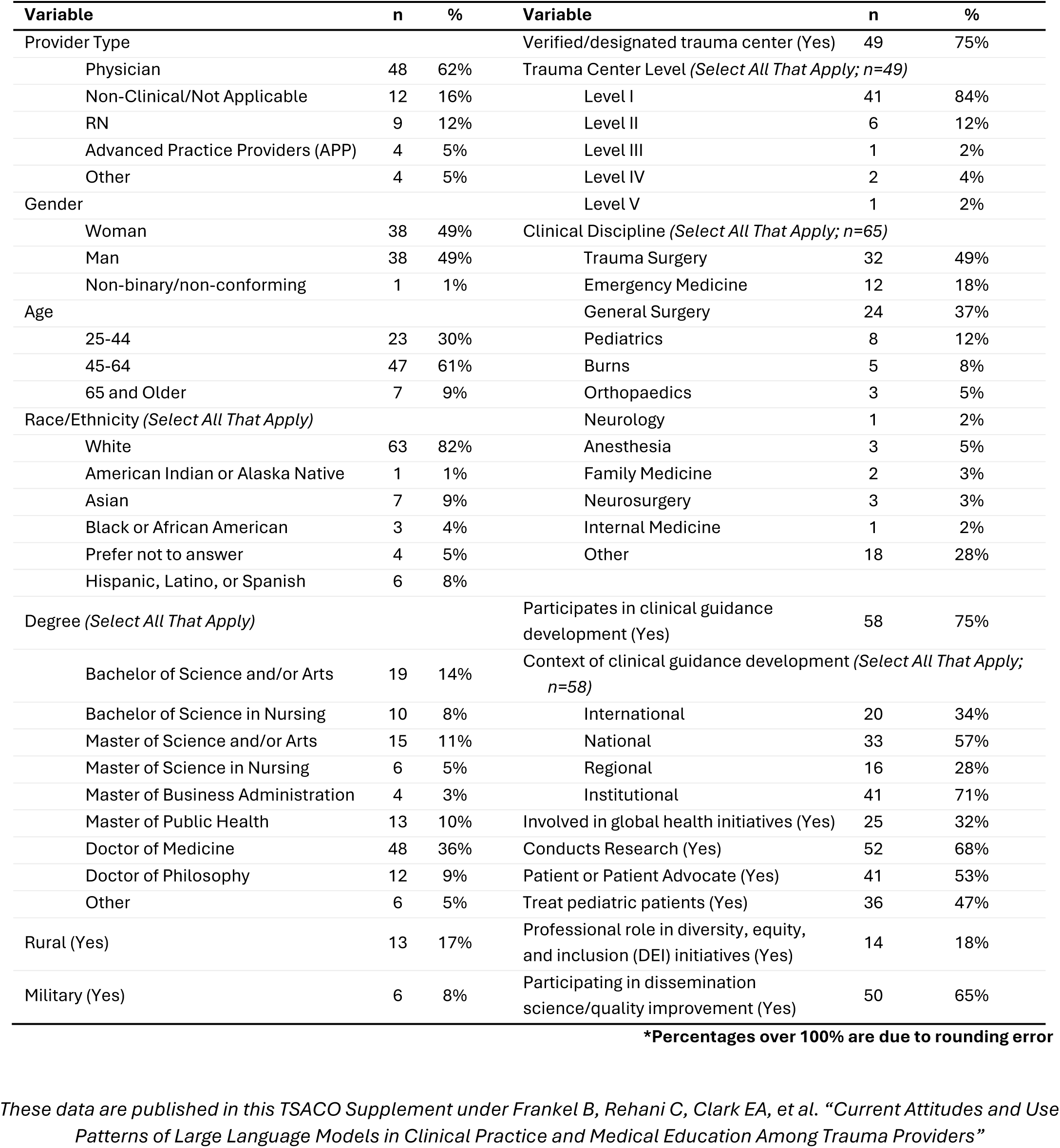

| **Variable** | **n** | **%** | **Variable** | **n** | **%** |
|---|---|---|---|---|---|
| Provider Type |  |  | Verified/designated trauma center (Yes) | 49 | 75% |
| Physician | 48 | 62% | Trauma Center Level *(Select All That Apply; n=49)* |  |  |
| Non-Clinical/Not Applicable | 12 | 16% | Level I | 41 | 84% |
| RN | 9 | 12% | Level II | 6 | 12% |
| Advanced Practice Providers (APP) | 4 | 5% | Level III | 1 | 2% |
| Other | 4 | 5% | Level IV | 2 | 4% |
| Gender |  |  | Level V | 1 | 2% |
| Woman | 38 | 49% | Clinical Discipline *(Select All That Apply; n=65)* |  |  |
| Man | 38 | 49% | Trauma Surgery | 32 | 49% |
| Non-binary/non-conforming | 1 | 1% | Emergency Medicine | 12 | 18% |
| Age |  |  | General Surgery | 24 | 37% |
| 25-44 | 23 | 30% | Pediatrics | 8 | 12% |
| 45-64 | 47 | 61% | Burns | 5 | 8% |
| 65 and Older | 7 | 9% | Orthopaedics | 3 | 5% |
| Race/Ethnicity *(Select All That Apply)* |  |  | Neurology | 1 | 2% |
| White | 63 | 82% | Anesthesia | 3 | 5% |
| American Indian or Alaska Native | 1 | 1% | Family Medicine | 2 | 3% |
| Asian | 7 | 9% | Neurosurgery | 3 | 3% |
| Black or African American | 3 | 4% | Internal Medicine | 1 | 2% |
| Prefer not to answer | 4 | 5% | Other | 18 | 28% |
| Hispanic, Latino, or Spanish | 6 | 8% |  |  |  |
| Degree *(Select All That Apply)* |  |  | Participates in clinical guidance development (Yes) | 58 | 75% |
| Bachelor of Science and/or Arts | 19 | 14% | Context of clinical guidance development *(Select All That Apply; n=58)* |  |  |
| Bachelor of Science in Nursing | 10 | 8% | International | 20 | 34% |
| Master of Science and/or Arts | 15 | 11% | National | 33 | 57% |
| Master of Science in Nursing | 6 | 5% | Regional | 16 | 28% |
| Master of Business Administration | 4 | 3% | Institutional | 41 | 71% |
| Master of Public Health | 13 | 10% | Involved in global health initiatives (Yes) | 25 | 32% |
| Doctor of Medicine | 48 | 36% | Conducts Research (Yes) | 52 | 68% |
| Doctor of Philosophy | 12 | 9% | Patient or Patient Advocate (Yes) | 41 | 53% |
| Other | 6 | 5% | Treat pediatric patients (Yes) | 36 | 47% |
| Rural (Yes) | 13 | 17% | Professional role in diversity, equity, and inclusion (DEI) initiatives (Yes) | 14 | 18% |
| Military (Yes) | 6 | 8% | Participating in dissemination science/quality improvement (Yes) | 50 | 65% |

**\*Percentages over 100% are due to rounding error**
*These data are published in this TSACO Supplement under Frankel B, Rehani C, Clark EA, et al. “Current Attitudes and Use Patterns of Large Language Models in Clinical Practice and Medical Education Among Trauma Providers”*

## Supplementary Item 3

### MoSCoW Method Results Venn Diagram

The figure illustrates participants’ categorization of information sources as essential (must), non-essential but valuable (should/could), and unsafe or unacceptable (won’t). Some information sources were placed into multiple categories during focus group discussions, reflecting differences in providers’ experiences, preferences, and comfort levels.

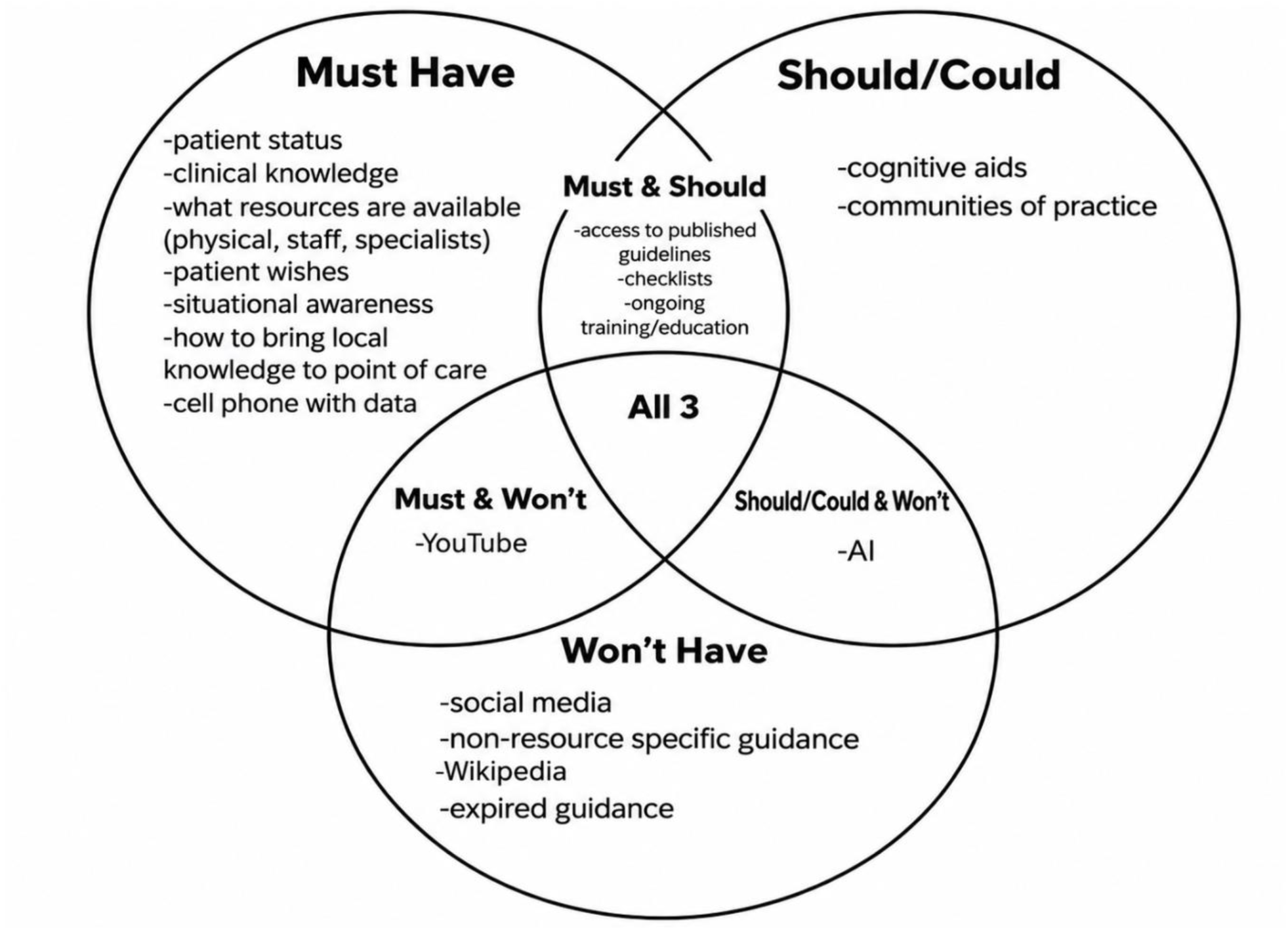

### Supplementary Item 4

#### Integration of Evidence-Informed and Practice-Informed Knowledge

The figure depicts potential approaches to integrating information sources discussed during focus groups. The bidirectional arrows illustrate the dynamic and context-dependent relationship between types of information sources during clinical decision-making.

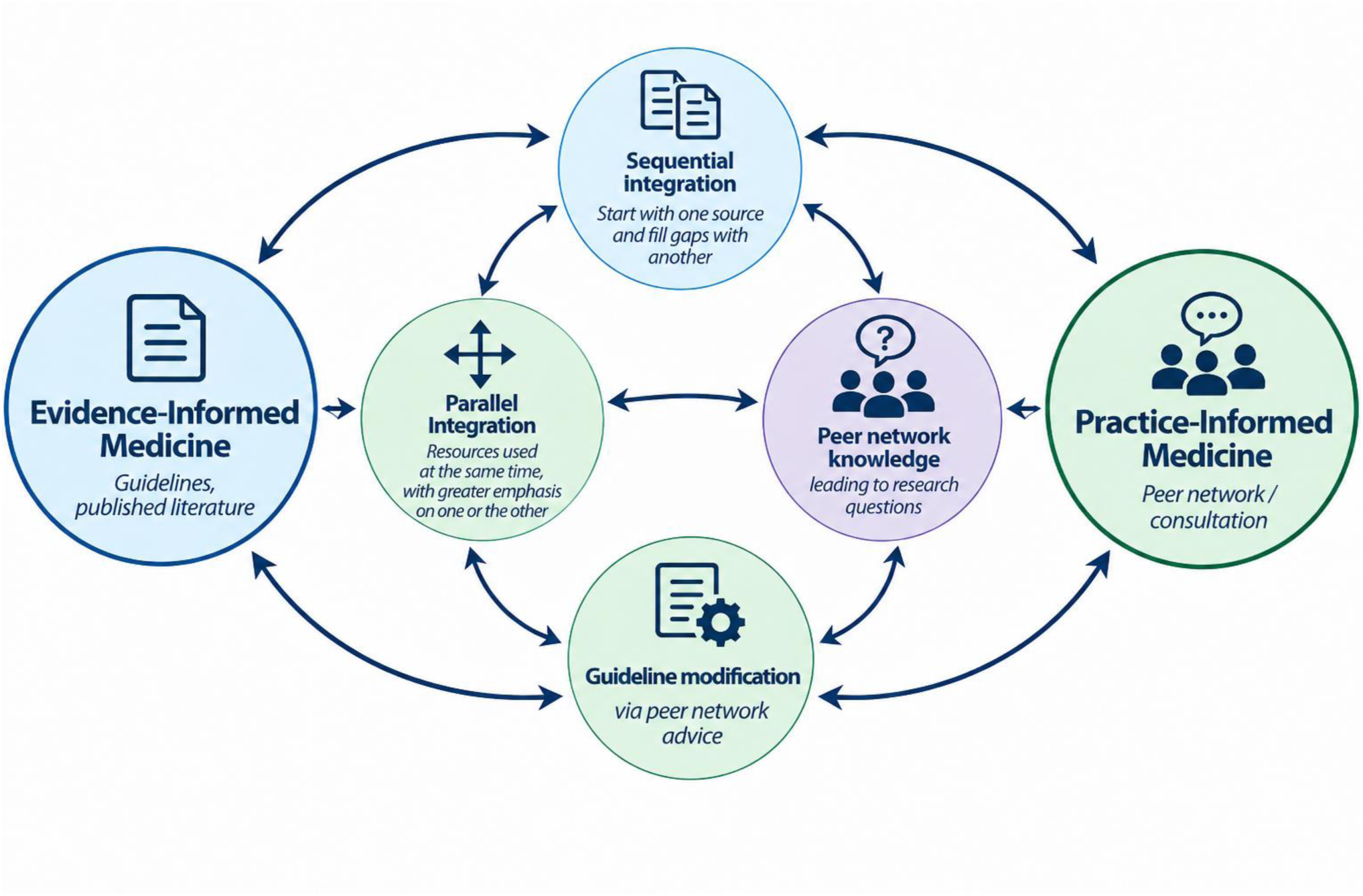

## REFERENCES

1. Patel B, Gheihman G, Katz JT, Begin AS, Solomon SR. Navigating Uncertainty in Clinical Practice: A Structured Approach. J Gen Intern Med. 2024 Apr 1;39(5):829–36. doi:10.1007/s11606-023-08596-4

2. Haimovich AD, Janke AT, Kocher KE, Mangus CW, Parsons AS, McCoy L, et al. Managing Clinical Uncertainty: Formalizing Management Reasoning in Emergency Care Delivery. Ann Emerg Med. 2026 May;87(5):578–85. doi:10.1016/j.annemergmed.2025.09.007 PubMed PMID: 41071138.

3. Madani A, Gips A, Razek T, Deckelbaum DL, Mulder DS, Grushka JR. Defining and Measuring Decision-Making for the Management of Trauma Patients. J Surg Educ. 2018;75(2):358–69. doi:10.1016/j.jsurg.2017.07.012 PubMed PMID: 28756147.

4. Kuhlenschmidt KM, Choi E, Moonmoon K, Blackwell J, Comish PB, Balentine C, et al. Provider Perception of Time During Trauma Resuscitation: A Prospective Quantitative Trauma Video Review Analysis. J Surg Res. 2022 Jun 1;274:207–12. doi:10.1016/j.jss.2021.12.048 PubMed PMID: 35190328.

5. Cook DA, Sorensen KJ, Wilkinson JM. Value and Process of Curbside Consultations in Clinical Practice: A Grounded Theory Study. Mayo Clin Proc. 2014 May 1;89(5):602–14. doi:10.1016/j.mayocp.2014.01.015 PubMed PMID: 24797642.

6. Wilson DJ, Wong GZ, Tignanelli C, Nix M, Moreno AN, LaGrone LN. TRAUMA: making trauma clinical guidance more implementable. Trauma Surg Acute Care Open. 2025 Sep 5;10(Suppl 5). doi:10.1136/tsaco-2024-001610 PubMed PMID: 10.1136/tsaco-2024-001610.

7. LaGrone LN, Stein DM, Wilson DJ, Bulger EM, Farley A, Rubiano AM, et al. Equitable and effective clinical guidance development and dissemination: trauma aims to lead the way. Trauma Surg Acute Care Open. 2024 Dec;9(1):e001338. doi:10.1136/tsaco-2023-001338

8. Clegg D, Barker R. CASE Method Fast-Track: A RAD Approach. 1st ed. Reading, England: Addison-Wesley Publishing Company; 1994. 207 p.

9. Racey M, Alliston P, Sherifali D, Sriskandarajah A, Sushko K, Lipscombe L. Co-Designing a postpartum diabetes prevention program after gestational diabetes mellitus: A MoSCoW prioritization workshop exercise. Diabetes Res Clin Pract. 2025 Jul;225:112269. doi:10.1016/j.diabres.2025.112269

10. Wilson DJ, Gellings JA, Zavala G, Steiner A, Kwan BM, Bixby PJ, et al. Conference Proceedings for the 2024 Design for Implementation: The Future of Trauma Research and Clinical Guidance Conference Series. Trauma Surg Acute Care Open. 2025 Sep 5;10(Suppl 5). doi:10.1136/tsaco-2024-001583 PubMed PMID: 10.1136/tsaco-2024-001583.

11. Wilson DJ, Gellings JA, Frankel B, Wong GZ, Punch LJ, Lang KL, et al. Conference proceedings for the 2025 Design for Implementation: The Future of Trauma Research and Clinical Guidance Conference Series. Trauma Surg Acute Care Open. 2025 Oct 15;10(Suppl 5). doi:10.1136/tsaco-2025-002059 PubMed PMID: 10.1136/tsaco-2025-002059.

12. Tong A, Sainsbury P, Craig J. Consolidated criteria for reporting qualitative research (COREQ): a 32-item checklist for interviews and focus groups. Int J Qual Health Care. 2007 Dec 1;19(6):349–57. doi:10.1093/intqhc/mzm042

13. Beltman S, Vosslamber SM, Molderink A, Noordzij ML. Toward the Design of an Energy Consumption Feedback System. Ergon Des. 2016 Jul 1;24(3):9–16. doi:10.1177/1064804615611283

14. Frankel B, et al. Current Attitudes and Use Patterns of Large Language Models in Clinical Practice and Medical Education Among Trauma Providers. Trauma Surgery & Acute Care Open [manuscript submitted, under review].

15. Pope C, Ziebland S, Mays N. Analysing qualitative data. BMJ. 2000 Jan 8;320(7227):114–6. doi:10.1136/bmj.320.7227.114 PubMed PMID: 10625273.

16. Hennink M, Hutter I, Bailey A. Qualitative Research Methods [Internet]. 2nd ed. SAGE publications; 2026 [cited 2026 Nov 2]. Available from: https://us2.sagepub.com/en-us/sam/book/qualitative-research-methods-2

17. Braun V, Clarke V. Using thematic analysis in psychology. Qual Res Psychol. 2006 Jan 1;3(2):77–101. doi:10.1191/1478088706qp063oa

18. Zhu S, Wang R, Darzi AJ, Zhang Y, Amer YS, Torabiardakani K, et al. Current knowledge on the adaptation of clinical practice guidelines: a scoping review. BMJ Evid-Based Med. 2026 Jul 21;31(4):254–68. doi:10.1136/bmjebm-2025-113925 PubMed PMID: 41390171.

19. Ranmuthugala G, Plumb JJ, Cunningham FC, Georgiou A, Westbrook JI, Braithwaite J. How and why are communities of practice established in the healthcare sector? A systematic review of the literature. BMC Health Serv Res. 2011 Oct 14;11(1):273. doi:10.1186/1472-6963-11-273

20. Noar AP, Jeffery HE, Subbiah Ponniah H, Jaffer U. The aims and effectiveness of communities of practice in healthcare: A systematic review. Ito T, editor. PLOS ONE. 2023 Oct 10;18(10):e0292343. doi:10.1371/journal.pone.0292343

